# Anatomy of the Middle Ramus of the Internal Superior Laryngeal Nerve: A Cadaveric Study of Terminal Branching and Mucosal Landmarks

**DOI:** 10.64898/2026.11.29.26369182

**Authors:** Elliana Kirsh DeVore, Mark Courey, Peak Woo, Jeffrey Laitman, Benjamin Laitman

## Abstract

**Objective:** Precise characterization of the terminal branching pattern of the internal superior laryngeal nerve (iSLN) may inform more accurate, landmark-guided targeting of its distal mucosal territory. This study evaluated the consistency and location of mucosal innervation supplied by the middle ramus of the iSLN in relation to reproducible endolaryngeal landmarks.

**Methods:** On both sides of 8 human cadaver specimens (16 sides), the iSLN and its branches were dissected from the greater cornu of the hyoid to their terminal mucosal endpoints in the larynx and pharynx. The distance between the terminal branches of the middle ramus and two endoscopically identifiable landmarks — the false vocal fold and the epiglottic petiole — was recorded for each side of each specimen.

**Results:** In all 16 specimens, the internal branch of the SLN divided into superior, middle, and inferior rami immediately deep to the thyrohyoid membrane. The middle ramus consistently distributed terminal fibers to the mucosa of the aryepiglottic and false vocal folds. Terminal fibers of the middle ramus were located a mean of 3.19 mm (95% CI 0.57) from the false vocal fold and 5.38 mm (95% CI 0.80) from the epiglottic petiole, with little variation across specimens and no relationship to thyroid cartilage size.

**Conclusions:** The middle ramus of the iSLN terminates in a reliable, reproducible location relative to the false vocal fold and epiglottic petiole. These landmarks are readily identified on office-based laryngoscopy. These findings provide an anatomic basis for more precisely directed, visually guided targeting of the distal iSLN distribution, an application we describe clinically in a companion report.

## Introduction

The larynx is innervated by branches of the vagus nerve, with complex coordination of afferent (sensory) and efferent (motor) pathways in the brainstem required for optimal physiological functioning. The internal branch of the superior laryngeal nerve (iSLN) classically represents the primary afferent component of innervation. In 1998, Sanders and Mu^1^ defined the distribution and branching pattern of the iSLN using a technique that clears soft tissue while counterstaining nerves. Their detailed map of the distribution of the iSLN revealed three major divisions of the nerve: the superior division serves the mucosa of the laryngeal surface of the epiglottis; the middle division supplies the true and false vocal folds, as well as the aryepiglottic fold; and the inferior division innervates the mucosa of the arytenoid region, subglottis, anterior wall of the hypopharynx, and upper esophageal sphincter. The areas with greatest innervation encompassed the laryngeal surface of the epiglottis, false vocal folds, and arytenoid region, primarily supplied by the middle ramus of the iSLN.^1,2^

The iSLN has particular importance in sensing threats to the airway and triggering protective reflexes, including the cough reflex. Irritation of unmyelinated chemoreceptor C-fibers in this area secretes factors that induce neurogenic inflammation, which in turn activates myelinated vagal fibers with relatively fast conduction speed to initiate the cough reflex within the brainstem.^3-5^ Sensory receptors, including transient receptor potential vanilloid 1 (TRPV1) and P2X3 purinergic receptors, are also concentrated in the supraglottis, namely the aryepiglottic folds, false folds and epiglottis.^6,7^ This corresponds to the areas served by the middle ramus of the iSLN.

This dense receptor field underlies clinical interest in the iSLN as a therapeutic target for laryngeal hypersensitivity syndromes, and clinical blockade of the nerve is used diagnostically and therapeutically for refractory chronic cough and related conditions.^8^ Current blockade techniques rely on “blind” percutaneous infiltration guided by palpation of external laryngeal landmarks (the thyrohyoid space and superior cornu of the thyroid cartilage) rather than on direct visualization or precise anatomic targeting of the nerve’s distal, mucosal distribution.^8-10^ Injection of steroid/analgesic in this area, rather than more proximal portion of the nerve, may serve as a direct approach to addressing the inflammatory environments at the nerve-epithelial interface. Furthermore, visualization of laryngeal structures while delivering the medication eliminates a certain element of uncertainty when evaluating treatment effect. However, prior anatomic descriptions have not related the terminal course of the middle ramus to landmarks that are readily and reproducibly identified on routine laryngoscopy. This information could guide a more precisely targeted, image-guided approach to the distal nerve.

We therefore performed a focused cadaveric anatomical study to characterize the consistency and location of mucosal innervation supplied by the middle ramus of the iSLN, measured in relation to two endoscopically identifiable landmarks: the false vocal fold and the epiglottic petiole.

## Materials and Methods

The Institutional Review Board of the Icahn School of Medicine at Mount Sinai approved the methodology of this study.

### Anatomic Dissection

On both sides of 8 human cadaver specimens (16 sides), the iSLN and its branches were dissected from the greater cornu of the hyoid to the terminal point within the mucosa of the larynx and pharynx. The internal branch of the superior laryngeal nerve was located just inferior and deep to the greater horn of the hyoid bone, traveling in an inferior and anterior direction. The nerve penetrated the thyrohyoid membrane before dividing into three terminal branches (Figure 1). These terminal branches were traced through the pharyngoepiglottic fold. Visualization of some inferior ramus branches required partial removal of the middle thyroid cartilage lamina. The terminal fibers were followed to their endpoints in the laryngeal and laryngopharyngeal mucosa, with their locations verified through direct examination of bisected head and neck specimens (Figure 2). The termination of the iSLN fibers was seen through a small incision in the mucosa (Figure 3). The distance between this point within the mucosa and the false fold and petiole was recorded for each side of each specimen.

**Figure 1.**
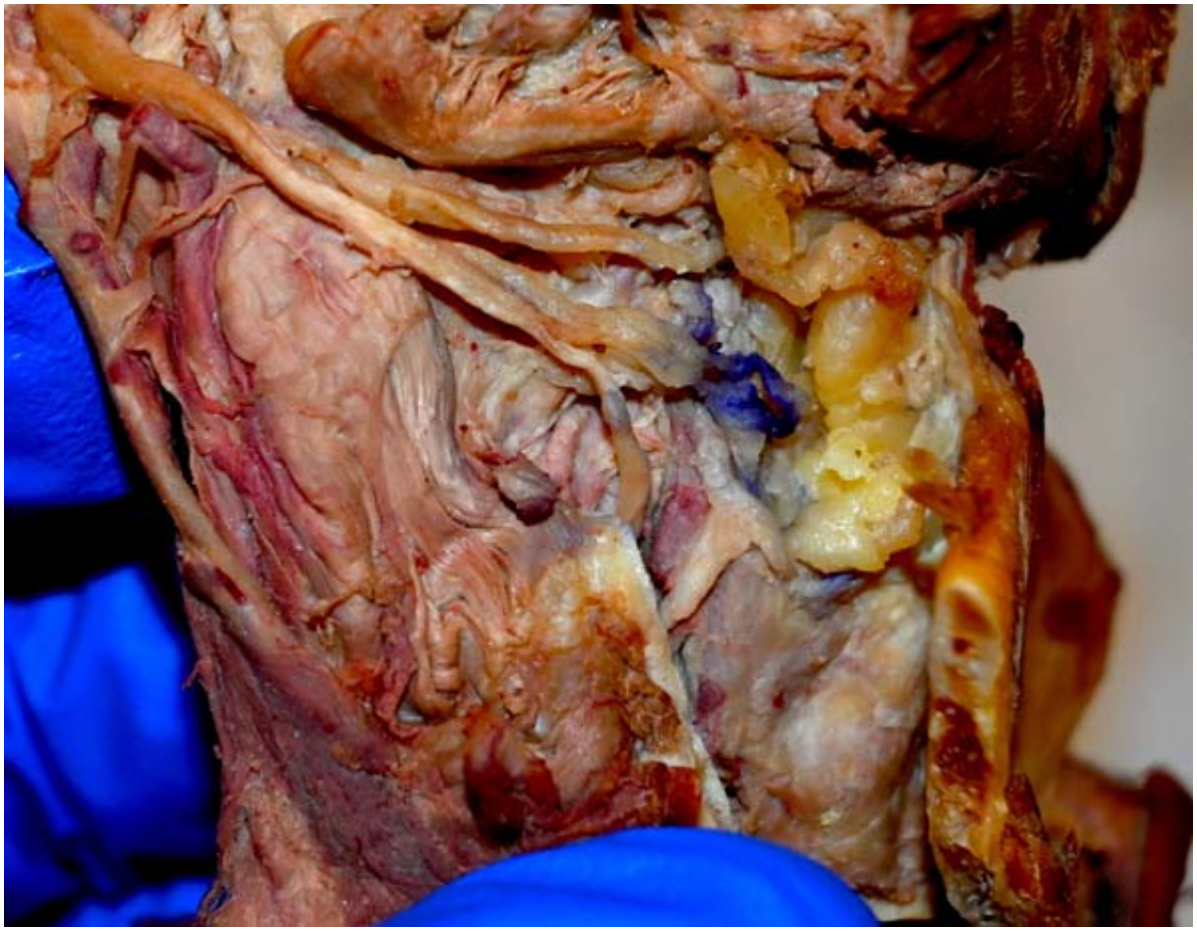
Dissection within the thyrohyoid membrane, demonstrating the three rami of the iSLN. The blue marker designates the middle branch. The thyroid ala has been cut to show the path of the inferior branch as it descends towards the pyriform and hypopharynx.

**Figure 2.**
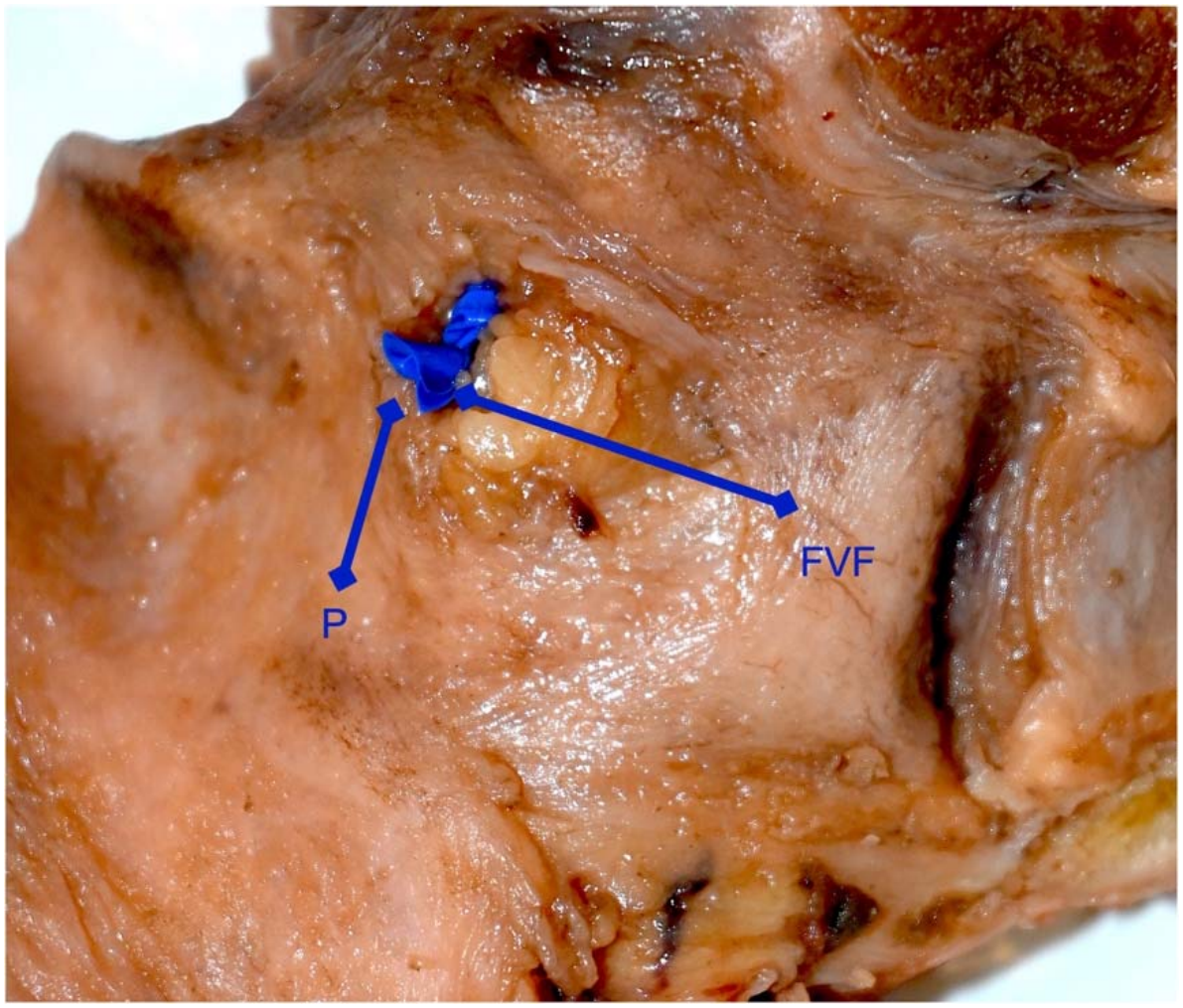
The terminal fibers of the middle branch, followed to their endpoints in the laryngeal and laryngopharyngeal mucosa, with locations verified through direct examination of bisected head and neck specimens. P: petiole; FVF: false fold vocal fold.

**Figure 3.**
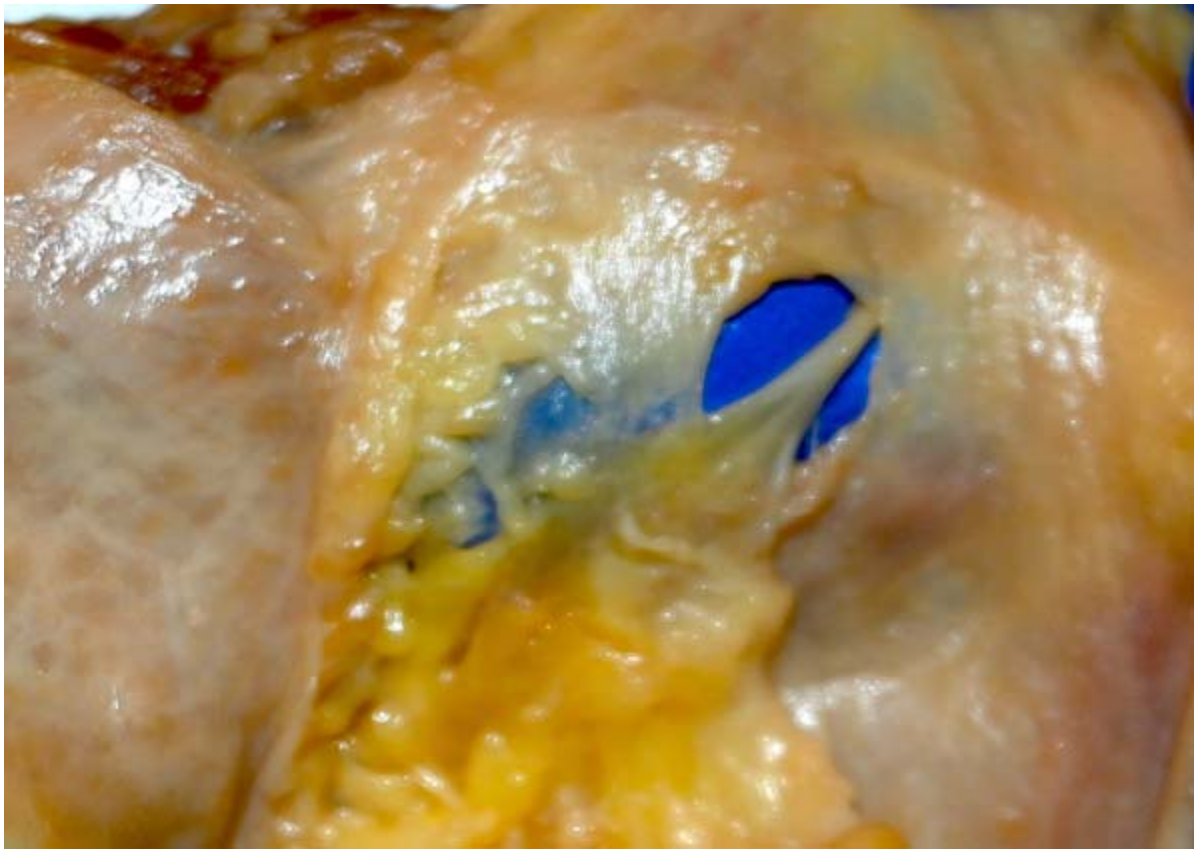
Dissection of the middle branch completed as far as possible until it arborizes within the mucosa.

### Data Analysis

The mean and 95% confidence interval for the distance between the middle branch terminal point within the mucosa and the false fold and petiole was calculated for each side of each specimen.

## Results

In 16 specimens (8 right, 8 left), the internal branch of the SLN split into superior, middle, and inferior rami immediately deep to the membrane. Fibers of the middle ramus of the iSLN distributed branches directly to the mucosa of the aryepiglottic and vestibular folds, in a distinct nerve bundle. The point of fiber termination was confirmed by direct observation of bisected specimens, described by measuring its distance from the false vocal fold and epiglottic petiole. There was little variation in the location of the distal middle branch, approximately 3.19 mm (95% CI 0.57) from the false vocal fold and 5.38 mm (95% CI 0.80) from the epiglottic petiole. This distance did not vary by size of the thyroid cartilage. Findings are summarized in Table 1.

**Table 1.** Consistency and location of termination of the middle ramus of the iSLN in relation to the false vocal fold and epiglottic petiole.

| **Anatomic Measurement (mm)** | **Mean** | **95% CI** |
|---|---|---|
| Thyroid notch to inferior border of thyroid cartilage | 19.25 | 1.90 |
| Thyroid ala height | 27.00 | 1.53 |
| Thyroid ala width | 40.50 | 4.54 |
| Terminal branches of middle ramus to false vocal fold | 3.19 | 0.57 |
| Terminal branches of middle ramus to petiole | 5.38 | 0.80 |

## Discussion

This cadaveric study demonstrates that the fibers of the middle ramus of the iSLN reliably and reproducibly terminate in the mucosa of the false vocal folds and aryepiglottic folds, at the false vocal fold and the epiglottic petiole. These reliable landmarks are readily identified on routine flexible laryngoscopy.

According to previous anatomic studies, the middle division of the human iSLN consists of four to six secondary branches and many tertiary branches that supply the aryepiglottic fold, the mucosa above the vocal fold, the laryngeal vestibulum, and the posterolateral aspects of the arytenoid cartilage.^1,2,11^ These arborize into countless interconnected terminal twigs, forming an extremely dense network in the mucosa of the false and aryepiglottic folds. Stephens et al. used the head of a pin to similarly examine the distinct course and distribution of the middle branch laryngoscopically, revealing its reliable innervation to the vestibular receptors in the laryngeal aditus and likely importance as a component of the laryngeal cough reflex.^2^ The present study contributes further information regarding the anatomic course of the nerve and the relation of its terminal fibers to easily discernable landmarks on laryngoscopy.

This anatomic relationship has direct clinical relevance. The highest density of laryngeal sensory receptors implicated in chronic cough and laryngeal hypersensitivity is found in the supraglottis, specifically the aryepiglottic folds, false folds and epiglottis.^10^ This reproducible anatomic landmark for the terminal middle ramus could permit more precisely targeted, visually guided treatment of this region than is possible with current landmark-based, blind percutaneous iSLN block techniques.^8-10^

This study has several limitations. The cadaveric anatomical study may not fully represent *in vivo* anatomy due to tissue fixation and post-mortem changes, and individual anatomical variation beyond our sample may exist. The sample size, while consistent with prior anatomic studies of this nerve, is small, and further work using additional specimens and complementary imaging modalities would strengthen confidence in the generalizability of these landmarks across diverse patient anatomy.

## Conclusion

This study demonstrates that the middle ramus of the internal superior laryngeal nerve provides consistent, anatomically predictable innervation to the false vocal folds and aryepiglottic folds, with terminal branches located at reproducible distances from key laryngeal landmarks. These findings provide an anatomic foundation for the development of more precisely, visually directed approaches to targeting the distal iSLN distribution for the management of laryngeal hypersensitivity and chronic cough.

## Data Availability

All data produced in the present work are contained in the manuscript

